# Towards an integrated clinical and implementation logic model of Mini-KIDS for early childhood stuttering: A multiphase mixed-methods study protocol

**DOI:** 10.64898/2026.12.04.26369680

**Authors:** Sébastien Finlay, Frédérique Poncet, Veerle Waelkens, Lucie Ménard, Ingrid Verduyckt

## Abstract

Mini-KIDS is a direct, child-centered intervention for preschool children who stutter. Although its therapeutic activities have been described, the pathways through which Mini-KIDS is hypothesized to produce clinical change and become part of standard practice have not been formally articulated or empirically examined. This multiphase mixed-methods study will accompany the first formal introduction of Mini-KIDS in Québec, Canada, and aims to develop and empirically refine an integrated clinical and implementation logic model of the intervention. Five complementary studies will generate evidence about the clinical and implementation pathways of Mini-KIDS, including implementation determinants, implementation strategies, clinical activities and hypothesized mechanisms of action, implementation mechanisms, parent acceptability, and clinical and implementation outcomes. Data will be generated with speech-language pathologists through longitudinal interviews, participative concept mapping, and longitudinal focus groups; with children and families through a prospective longitudinal observational study of Mini-KIDS in routine care; and with parents through individual interviews. Findings will be integrated using the Implementation Research Logic Model with Clinical Intervention as an organizing structure to specify hypothesized relationships within and between clinical and implementation pathways. The resulting logic model will provide an empirically informed account of how Mini-KIDS is hypothesized to produce clinical change and become integrated into routine practice, generating testable hypotheses to guide its future implementation, evaluation, and refinement in Québec and other healthcare contexts.

## 1 Introduction

Developmental stuttering, hereafter referred to as stuttering, is a speech condition characterized by involuntary disruptions in the flow of speech, including sound and syllable repetitions, prolongations, and blocks (Bloodstein et al., 2021). It typically emerges during the early years of development, with most children who begin to stutter doing so before 5 years of age (Yairi & Ambrose, 2013). Community-based longitudinal data suggest that stuttering is relatively common during this period, with cumulative incidence estimates of 8.5% by 3 years of age and 11.2% by 4 years of age (Reilly et al., 2013; Reilly et al., 2009). For many children, stuttering resolves naturally, with approximately 65% no longer meeting clinical criteria for stuttering by 7 years of age (Kefalianos et al., 2017), a proportion that remains similar at follow-up into adolescence (Einarsdóttir et al., 2024). Although several characteristics have been associated with persistence or recovery, their prognostic value remains insufficient to predict an individual child’s developmental course with certainty (Singer et al., 2020; Sugathan & Maruthy, 2021).

The potential impact of early stuttering extends beyond observable speech disruptions. More negative communication attitudes have been documented in preschool children who stutter (CWS) compared with their non-stuttering peers, with between-group differences tending to increase with age (Guttormsen et al., 2015). These communication attitudes appear to be only weakly related to observable features of stuttering, suggesting that young children’s experiences of their communication may not map directly onto the behavioral characteristics of their stuttering (Millager et al., 2023; Winters & Byrd, 2021). During early childhood, stuttering has also been associated with differences in emotional regulation and increased risks of social withdrawal and victimization (Rasoli Jokar et al., 2026). As children enter the school years, CWS may experience additional challenges in peer relationships and school adjustment, including greater peer rejection and poorer academic outcomes (Berchiatti et al., 2020). Beyond these social and academic experiences, communication attitudes, anxiety, and the broader impact of stuttering also represent important concerns during the school-age years (Bernard et al., 2022; Johnson et al., 2023). For those whose stuttering persists, effects can extend across the lifespan, affecting education, employment, income, social functioning, and quality of life, with impacts comparable to those reported for diabetes, cardiovascular disease, and cancer (Norman et al., 2023).

### 1.1 Understanding how early stuttering interventions work

Early speech intervention is thus widely recommended as the first-line treatment for early childhood stuttering and is considered a standard component of clinical management internationally (Brundage et al., 2021; Edwards et al., 2025). The importance attributed to early clinical intervention is reflected in international speech language pathology practice: among childhood communication disorders, early stuttering was identified by clinicians, alongside pediatric dysphagia, as “requiring urgent input for a positive outcome” (p.12) (McGill et al., 2021).

A range of intervention approaches are available for preschool CWS, including the Lidcombe Program, RESTART Demands and Capacities Model (RESTART-DCM), Palin Parent-Child Interaction Therapy (Palin PCI), the Westmead Program, and Mini-KIDS (see Sjøstrand et al., 2024, for a review of these programs and their treatment components). These programs differ substantially in their treatment activities and in what they require from children, parents, and clinicians (Onslow et al., 2026; Sjøstrand et al., 2024). For example, Sjøstrand et al. (2024) identified 61 unique treatment components across early childhood stuttering programs, spanning speech, language, interaction, reactions, coping, information, and everyday life. Although this diversity provides clinicians with multiple therapeutic options, evidence remains limited regarding which treatment components should be prioritized for which children and families, complicating efforts to provide individualized, evidence-based care rather than relying on a single treatment program across children and families (Greenwell & Walsh, 2021). As Bernstein Ratner (2018) argues, “because it is reasonable to assume that no one therapy will work for everyone equally well, EBP [evidence-based practice] does not end with selecting a therapy” (p.7). Navigating this landscape therefore requires more than knowledge of which interventions are available or evidence that they are effective; it requires understanding what different treatment components are intended to change, for whom, and through which processes (Ratner & Brundage, 2025; Van Eerdenbrugh et al., 2023). Yet, while early stuttering interventions can produce beneficial outcomes, particularly reductions in observable stuttering (Brignell et al., 2021; Sjøstrand et al., 2021), considerably less is known about how their constituent activities bring about change (Onslow et al., 2026).

This limited understanding of how intervention activities produce change reflects a broader challenge in the development and evaluation of complex interventions. Rehabilitation interventions have long been described as “black boxes”, or even “russian dolls”, in which multiple treatments and treatment components are nested within broader intervention programs, making it difficult to determine which components contribute to change and through which processes (Whyte & Hart, 2003). Demonstrating that an intervention produces beneficial outcomes does not, in itself, explain how those outcomes were generated or which components and processes contributed to change (Van Stan et al., 2021). Contemporary guidance for complex intervention research therefore emphasizes the importance of examining not only intervention effects, but also the processes and mechanisms through which interventions produce change and their interactions with context (Skivington et al., 2021). Making these relationships explicit is therefore important for understanding, refining, replicating, and ultimately implementing complex interventions.

To address this challenge, program evaluation scholars have emphasized the importance of making intervention theories explicit. A program theory articulates how and why an intervention is expected to produce its intended outcomes by specifying the assumptions and hypothesized relationships underlying the intervention (Chen, 2014). Davidoff et al. (2015) highlight the value of this articulation, arguing that “what the development of a programme theory can achieve is to shift improvement practitioners’ thinking from the implicit to the explicit, thus giving voice to the (often unrecognised) assumptions that guide their interventions” (p.3). This need has also been recognized specifically in stuttering intervention research. Ratner and Brundage (2025) argue that, in order to advance evidence-based practices in the field of stuttering research, “theoretical underpinning and a quest to identify mechanisms of change should guide [stuttering] therapy development and refinement” (p.4). One approach to articulating such program theories is through the development of logic models (LMs), which provide a structured representation of the relationships between intervention activities, mechanisms, and intended outcomes (Cooksy et al., 2001).

However, understanding how an intervention is expected to produce clinical change addresses only part of the challenge. Interventions must also be adopted and integrated into routine practice, processes that are shaped by characteristics of the intervention, the individuals involved, and the contexts in which implementation occurs (Damschroder, Reardon, Widerquist, et al., 2022; Douglas et al., 2022). This implementation challenge is also increasingly recognized within stuttering research. In identifying priorities for future stuttering research, Chang et al. (2025) noted that “beyond improvements in basic and clinical knowledge, substantial concern was voiced about a need to study implementation science in stuttering treatment” (p. 25). Similar to the clinical “black box,” implementation science has increasingly emphasized that identifying determinants, selecting implementation strategies, and measuring implementation outcomes does not, on its own, explain how or why implementation succeeds or fails (Lewis et al., 2024; Proctor et al., 2023). Just as an explicit clinical theory can specify how intervention activities are expected to produce clinical change, an explicit implementation theory can specify how determinants, strategies, mechanisms, and context are hypothesized to interact in shaping implementation outcomes.

Clinical and implementation processes, however, are inherently interconnected: whether an intervention produces its intended outcomes in routine practice depends not only on its clinical mechanisms, but also on whether and how its activities are adopted, adapted, and delivered within a particular context (Chiaravalloti & Alexander, 2023; Roseen et al., 2025). At the same time, characteristics of the clinical intervention itself may facilitate or constrain its implementation (Damschroder, Reardon, Widerquist, et al., 2022; Van Stan et al., 2023). Considering clinical and implementation processes together may therefore provide a more comprehensive explanation of how an intervention is expected to achieve its intended outcomes in real-world settings (Skivington et al., 2021). Integrating these assumptions within a single LM offers a means of making their hypothesized relationships explicit, examining where clinical and implementation processes interact, and progressively refining these relationships as empirical evidence accumulates (Smith et al., 2020). In this context, Mini-KIDS offers a particularly relevant intervention through which to examine the intersection of clinical and implementation processes.

### 1.2 Mini-KIDS as an intervention for early stuttering

Mini-KIDS (Kindern Dürfen Stottern; “Children Are Allowed to Stutter”) provides a relevant case for examining clinical and implementation processes together. It is a direct, child-centered intervention for preschool CWS. Central to the approach is the premise that attempts to avoid or suppress stuttering may contribute to negative reactions and struggle, whereas openly acknowledging and allowing stuttering may counteract these processes (Sønsterud & Węsierska, 2023; Waelkens, 2025).

Several features make Mini-KIDS particularly relevant to the clinical and implementation questions outlined above. In Québec, Canada, interest in the approach had emerged within the province’s community of practice in stuttering and cluttering, a professional network bringing together more than 300 speech-language pathologists (SLPs), leading to its first formal introduction to the Québec speech-language pathology community. At the same time, the empirical evidence base for Mini-KIDS remains limited (Leclercq et al., 2024), and the relationships linking its clinical activities, hypothesized mechanisms, and intended outcomes have not been formally specified within an explicit program theory or logic model, nor empirically examined. Similarly, little is known about the determinants, strategies, and mechanisms shaping its integration into routine clinical practice or about clinicians’ and families’ experiences with its implementation. Its introduction in Québec therefore provides an opportunity to examine and empirically refine its clinical and implementation logic as the approach enters a new healthcare context.

### 1.3 Objectives

To address these haps, this study aims to develop and empirically refine an integrated clinical and implementation LM for Mini-KIDS in Québec, Canada. Specifically, the study will (a) articulate and empirically refine hypothesized pathways through which Mini-KIDS may produce change for children and families; (b) examine how the approach is adopted and enacted in routine clinical practice, including the contextual determinants, implementation mechanisms, strategies, and outcomes that shape this process; and (c) generate empirically informed hypotheses about the relationships within and between these clinical and implementation pathways to guide the future evaluation, implementation, and refinement of Mini-KIDS.

## 2 Methods and Analysis

### 2.1 Study context and overall design

This multiphase mixed-methods study, called *Mini-KIDS in Québec*, is designed to develop and progressively refine an integrated clinical and implementation LM for Mini-KIDS as it is introduced into practice in Québec, Canada. The evaluation comprises five interconnected studies, each generating complementary evidence to inform specific components and hypothesized relationships within the LM.

**Study 1** examines determinants influencing SLPs’ adoption and integration of Mini-KIDS into clinical practice, and how these determinants evolve over the first year following training. **Study 2** identifies and prioritizes implementation strategies through a participatory concept mapping approach. **Study 3** examines how Mini-KIDS is enacted in clinical practice, including its clinical components and hypothesized clinical and implementation mechanisms. **Study 4** examines changes in clinical trajectories among children and families receiving Mini-KIDS in routine care. **Study 5** explores parents’ acceptability of Mini-KIDS and their experiences of the approach. Together, these studies generate evidence addressing the clinical pathway, the implementation pathway, and relationships between them; findings will subsequently be integrated to develop and empirically refine the LM.

The evaluation was initiated alongside the first formal introduction of Mini-KIDS in the province of Québec, Canada. In December 2025, a 21-hour Mini-KIDS training was delivered by the author of the Mini-KIDS treatment manual (VW) to 33 SLPs practicing across the province. Following the training, participating SLPs had access to French translations of the Mini-KIDS treatment manual and accompanying activity suggestions. Beyond translation of these materials, no adaptations were made to the intervention specifically for the Québec context. This training constituted the initial implementation activity around which the project is organized.

### 2.2 The Mini-KIDS intervention

Mini-KIDS is situated within the stuttering modification tradition, which has a long history in stuttering intervention and includes therapeutic principles such as desensitization to stuttering, reducing avoidance and negative reactions, and modifying moments of stuttering (Prins & Ingham, 2009). Thus, the therapeutic principles and activities incorporated within Mini-KIDS are not themselves novel. Rather, Mini-KIDS represents a specific adaptation and organization of these principles for preschool CWS and their parents. Mini-KIDS was adapted from the KIDS model, originally developed for school-aged children, and is intended for delivery by SLPs who have received specific training in the approach (Kohmäscher et al., 2023; Waelkens, 2025)

Mini-KIDS pursues three overarching aims: reducing stuttering, supporting the psychological well-being of the child and parents, and supporting balance within the child’s sensitive speech system by addressing factors that may contribute to imbalance (Waelkens, 2025). Accordingly, intervention planning begins with an assessment of the child’s stuttering and of child and parent reactions to stuttering, as well as potentially relevant risk factors. When indicated, clinicians may also address these factors using strategies consistent with indirect approaches to early stuttering intervention, such as those described within RESTART-DCM and Palin PCI. Mini-KIDS therefore combines a direct focus on stuttering and reactions to stuttering with individualized attention to factors within the child’s communication environment that may warrant intervention.

Mini-KIDS is designed for children aged 2 to 6 years and is delivered in partnership with parents. For children aged approximately 4 to 6 years, the intervention is organized around four phases: desensitization, identification, modification, and generalization. For younger children, the identification phase is generally omitted, although progression through the phases is guided by the child’s developmental level and individual needs rather than age alone (Waelkens, 2025). Desensitization represents a central component of Mini-KIDS and aims to foster open and accepting communication about stuttering among the child, parents, and broader environment, while supporting both children and parents in becoming comfortable with the presence of stuttered speech. Pseudo-stuttering, (i.e. intentional stuttering) is introduced as early as is acceptable to the child and parents and is introduced progressively, beginning in less demanding contexts, such as intentional stuttering on nonwords, and progressively extending to natural conversation. For children aged 4 to 6 years, the SLP, parents, and eventually the child may all engage in pseudo-stuttering. Parents are encouraged to transfer these activities into everyday communication contexts early in intervention, typically through brief periods of practice at home.

During the identification phase, children learn to recognize stuttered speech and identify characteristics resembling their own stuttering. During modification, they are introduced to activities derived from pull-outs that involve experimenting with and varying tension during ongoing moments of stuttering, as well as exploring repetitions that feel easier or less effortful to the child (Van Riper, 1972). Generalization focuses on supporting children and parents in applying what they have learned independently in everyday communication. Importantly, progression through and completion of Mini-KIDS are not contingent on the complete absence of stuttering. Rather, the approach aims to support children and parents in developing the knowledge and skills they need to respond to stuttering independently when it occurs (Waelkens, 2025).

Mini-KIDS is not prescribed as a rigid treatment protocol. Although the manual provides benchmarks to guide progression through intervention phases, clinicians retain substantial flexibility in selecting activities, materials, and the pace of intervention according to the child’s development, interests, responses, and family context. Treatment is typically provided to individual children and their families, either in person or through telepractice. No fixed treatment dose, session duration, or total number of sessions is prescribed, although sessions are commonly provided at regular intervals, such as weekly. Clinicians are provided with a treatment manual and examples of therapeutic activities but are encouraged to use their own materials and adapt activities to the interests of the child. Throughout intervention, activities are discussed at a level accessible to the child, and the child’s understanding and willingness to participate are considered when introducing and progressing therapeutic activities.

### 2.3 Theoretical, model, and framework selection

Multiple theories, models, and frameworks (TMFs) are used across the five studies to address complementary aspects of the clinical and implementation pathways under investigation. Table 1 summarizes the TMFs used, their application within the study, and their respective roles as classified according to the SELECT-IT meta-framework proposed by Fontaine et al. (2025).

**Table 1.**
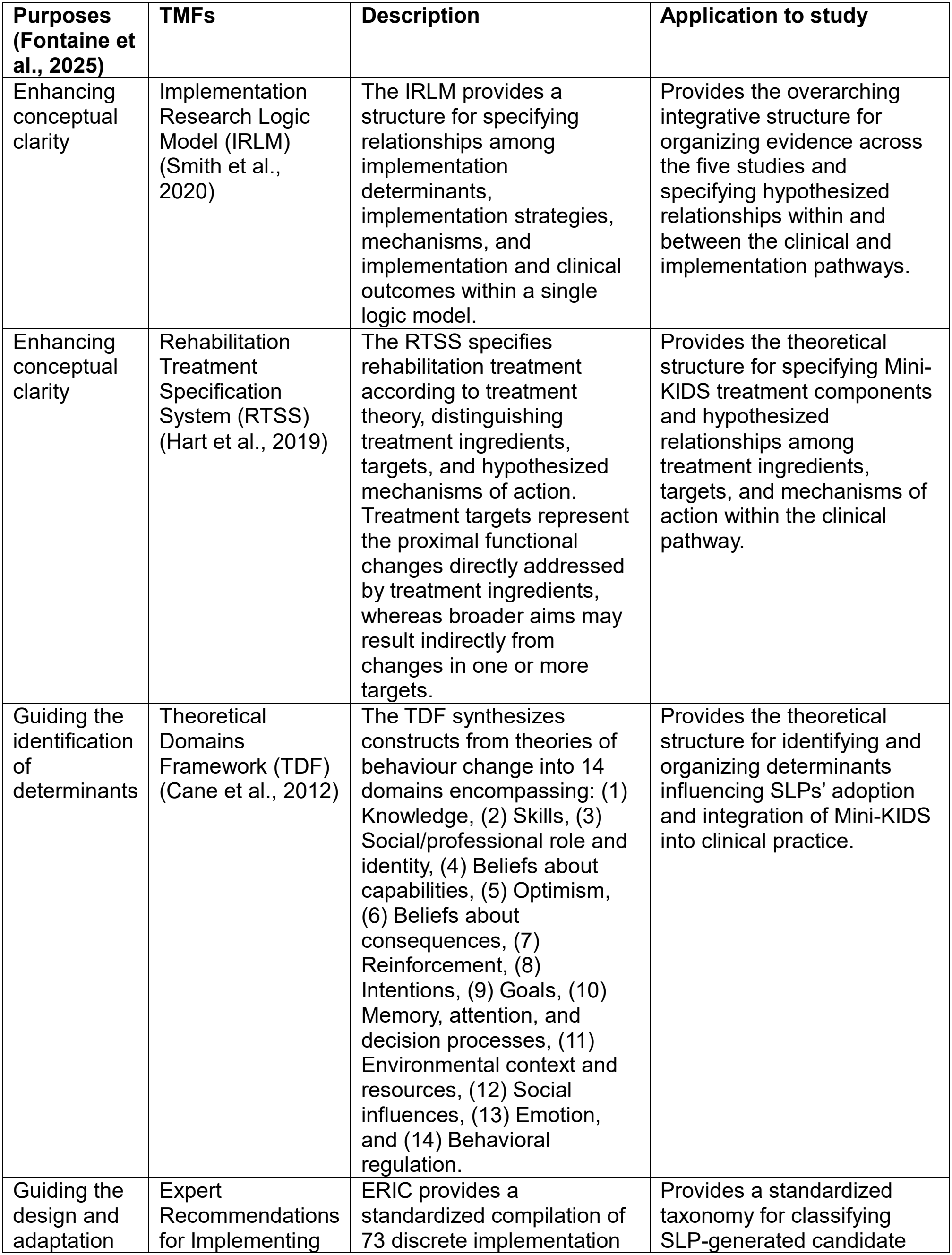
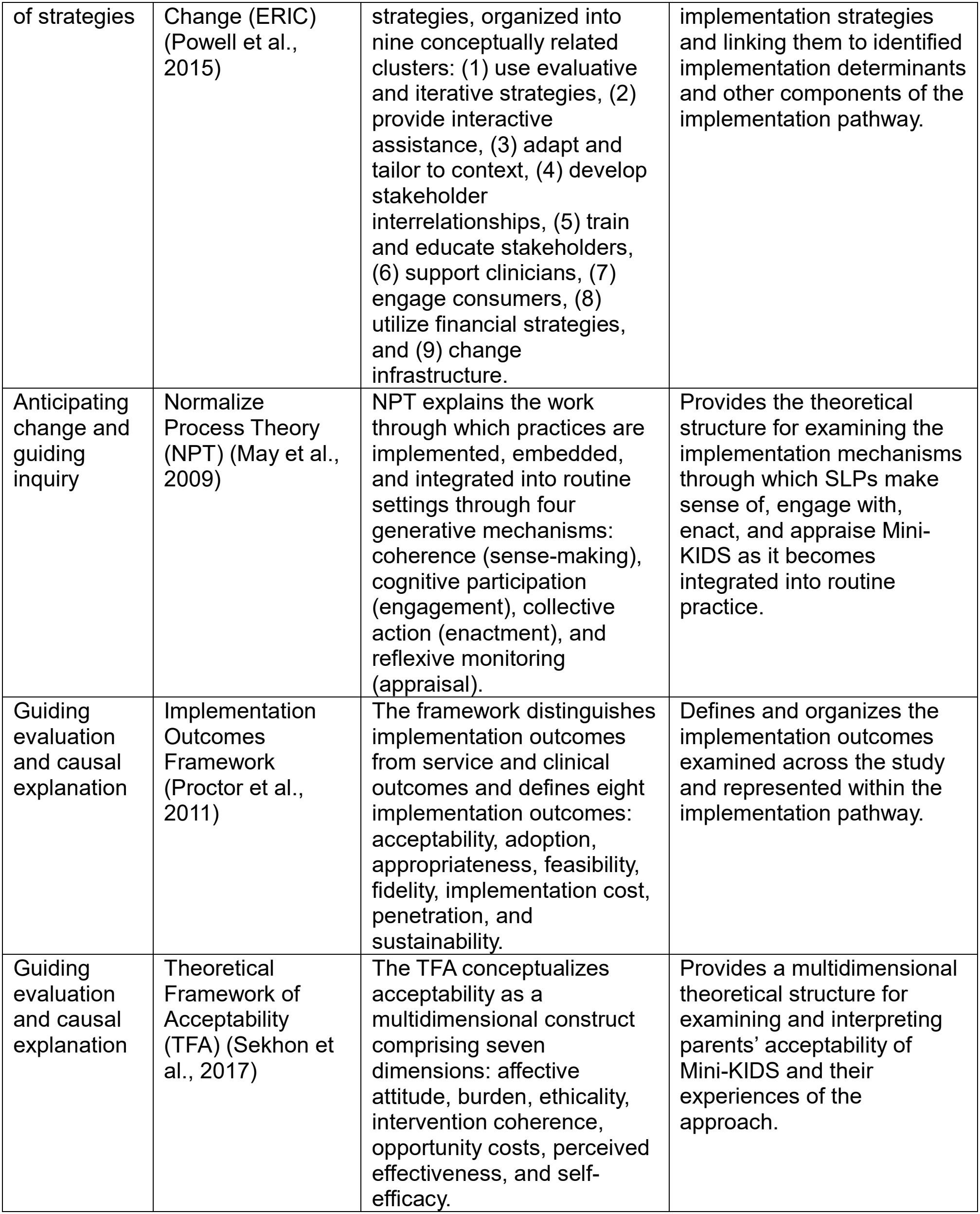
TMFs and their application within the study.

| **Purposes (Fontaine et al., 2025)** | **TMFs** | **Description** | **Application to study** |
|---|---|---|---|
| Enhancing conceptual clarity | Implementation Research Logic Model (IRLM) (Smith et al., 2020) | The IRLM provides a structure for specifying relationships among implementation determinants, implementation strategies, mechanisms, and implementation and clinical outcomes within a single logic model. | Provides the overarching integrative structure for organizing evidence across the five studies and specifying hypothesized relationships within and between the clinical and implementation pathways. |
| Enhancing conceptual clarity | Rehabilitation Treatment Specification System (RTSS) (Hart et al., 2019) | The RTSS specifies rehabilitation treatment according to treatment theory, distinguishing treatment ingredients, targets, and hypothesized mechanisms of action. Treatment targets represent the proximal functional changes directly addressed by treatment ingredients, whereas broader aims may result indirectly from changes in one or more targets. | Provides the theoretical structure for specifying Mini-KIDS treatment components and hypothesized relationships among treatment ingredients, targets, and mechanisms of action within the clinical pathway. |
| Guiding the identification of determinants | Theoretical Domains Framework (TDF) (Cane et al., 2012) | The TDF synthesizes constructs from theories of behaviour change into 14 domains encompassing: (1) Knowledge, (2) Skills, (3) Social/professional role and identity, (4) Beliefs about capabilities, (5) Optimism, (6) Beliefs about consequences, (7) Reinforcement, (8) Intentions, (9) Goals, (10) Memory, attention, and decision processes, (11) Environmental context and resources, (12) Social influences, (13) Emotion, and (14) Behavioral regulation. | Provides the theoretical structure for identifying and organizing determinants influencing SLPs’ adoption and integration of Mini-KIDS into clinical practice. |
| Guiding the design and adaptation of strategies | Expert Recommendations for Implementing Change (ERIC) (Powell et al., 2015) | ERIC provides a standardized compilation of 73 discrete implementation strategies, organized into nine conceptually related clusters: (1) use evaluative and iterative strategies, (2) provide interactive assistance, (3) adapt and tailor to context, (4) develop stakeholder interrelationships, (5) train and educate stakeholders, (6) support clinicians, (7) engage consumers, (8) utilize financial strategies, and (9) change infrastructure. | Provides a standardized taxonomy for classifying SLP-generated candidate implementation strategies and linking them to identified implementation determinants and other components of the implementation pathway. |
| Anticipating change and guiding inquiry | Normalize Process Theory (NPT) (May et al., 2009) | NPT explains the work through which practices are implemented, embedded, and integrated into routine settings through four generative mechanisms: coherence (sense-making), cognitive participation (engagement), collective action (enactment), and reflexive monitoring (appraisal). | Provides the theoretical structure for examining the implementation mechanisms through which SLPs make sense of, engage with, enact, and appraise Mini-KIDS as it becomes integrated into routine practice. |
| Guiding evaluation and causal explanation | Implementation Outcomes Framework (Proctor et al., 2011) | The framework distinguishes implementation outcomes from service and clinical outcomes and defines eight implementation outcomes: acceptability, adoption, appropriateness, feasibility, fidelity, implementation cost, penetration, and sustainability. | Defines and organizes the implementation outcomes examined across the study and represented within the implementation pathway. |
| Guiding evaluation and causal explanation | Theoretical Framework of Acceptability (TFA) (Sekhon et al., 2017) | The TFA conceptualizes acceptability as a multidimensional construct comprising seven dimensions: affective attitude, burden, ethicality, intervention coherence, opportunity costs, perceived effectiveness, and self-efficacy. | Provides a multidimensional theoretical structure for examining and interpreting parents’ acceptability of Mini-KIDS and their experiences of the approach. |

### 2.4 Study 1: Determinants of Mini-KIDS implementation

#### Aim

To identify implementation determinants influencing the adoption and integration of Mini-KIDS into clinical practice in Québec and examine how their influence changes during the first year following training.

#### Design

Longitudinal qualitative study involving two waves of individual semi-structured interviews. The first wave will occur within two months of training to explore participants’ initial perceptions of Mini-KIDS, anticipated barriers and facilitators to implementation, and early experiences using the approach, if applicable. The second wave will occur approximately 12 months post-training to examine changes in implementation determinants and how participants’ experiences integrating Mini-KIDS into their clinical practice.

#### Participants

All SLPs who completed the initial Mini-KIDS training will be invited to participate in each wave of interviews.

#### Dala collection and analysis

Semi-structured interview guides will informed by the Theoretical Domains Framework (TDF) (Atkins et al., 2017). Interviews will be audio-recorded and transcribed verbatim. Data will be managed and coded using LibreQDA, and analysis will combine deductive and inductive approaches (Gale et al., 2013). Data will first be coded deductively according to the 14 TDF domains. Within each domain, inductive analysis will then be used to identify Mini-KIDS-specific determinants, preserving context-specific patterns within the broader theoretical structure of the TDF. Identified determinants will subsequently be characterized according to the valence and strength of their influence on implementation using an adapted rating approach informed by CFIR analytic methods, ranging from −2 (strong barrier) to +2 (strong facilitator), with 0 indicating a neutral or mixed influence (Damschroder, Reardon, Opra Widerquist, et al., 2022; McGowan et al., 2020). Findings will then be compared across interview waves to examine changes in the presence and influence of determinants over the first year of implementation.

### 2.5 Study 2: Implementation strategies for Mini-KIDS

#### Aim

To identify, conceptually organize, and prioritize implementation strategies that may support the adoption and integration of Mini-KIDS into clinical practice in Québec.

#### Design

Participatory concept mapping approach (PCMA) involving idea generation, sorting and rating (Kane & Trochim, 2007).

#### Participants

All SLPs who completed the initial Mini-KIDS training will be invited to participate in the concept mapping activities.

#### Data collection and analysis

Participants will first be invited to generate responses to the focus prompt: “To support the implementation of the Mini-KIDS approach in Québec clinical settings, we should…”. Generated statements will be consolidated by the research team to remove duplicates, clarify wording, and produce a final set of distinct implementation strategy statements while preserving participants’ intended meaning. Participants will subsequently sort the statements individually into groups according to their perceived similarity, label each group, and rate each statement for its perceived importance and feasibility using 5-point Likert scales.

Sorting data will be used to generate a statement-by-statement similarity matrix, which will be analyzed using multidimensional scaling and hierarchical cluster analysis to produce a concept map representing how participants conceptualize potential implementation strategies (Finlay, Lamoureux, et al., 2025; Kane & Trochim, 2007). The number and interpretation of clusters will be determined through examination of candidate cluster solutions, participants’ sorting patterns and labels, and conceptual coherence. Descriptive statistics will be used to summarize statement- and cluster-level importance and feasibility ratings and to examine their joint prioritization. Following completion of the PCMA analysis, individual strategy statements will be mapped by the research team to the Expert Recommendations for Implementing Change (ERIC) taxonomy to characterize them using standardized implementation strategy terminology and facilitate their integration within the implementation pathway (Powell et al., 2015).

### 2.6 Study 3: Clinical components and implementation mechanisms of Mini-KIDS

#### Aim

To characterize Mini-KIDS treatment components and the hypothesized relationships among their ingredients, targets, and mechanisms of action, and to examine the implementation mechanisms through which the approach becomes integrated into routine clinical practice during the first year following training.

#### Design

Longitudinal qualitative study involving three parallel series of focus groups conducted over a one-year period. Each series will include five focus groups held approximately every three months. Focus groups will be conducted using a realist-informed interviewing approach (Manzano, 2016). Early discussions will emphasize eliciting participants’ accounts and explanations of what they do in practice and how they understand change to occur. As data collection progresses, emerging interpretations will increasingly be presented to participants for discussion, allowing them to confirm, challenge, elaborate on, and refine these interpretations. Data collection and analysis will therefore proceed iteratively, with emerging interpretations informing subsequent focus groups.

#### Participants

Three groups of approximately four SLPs who completed the initial Mini-KIDS training in Québec will be recruited. Two groups will consist of SLPs working in public rehabilitation settings, while one group will consist of SLPs working in private practice.

#### Data collection and analysis

Focus groups will explore participants’ experiences delivering Mini-KIDS, the clinical activities they use, the changes these activities are intended to produce, their explanations of how these changes are expected to occur, and how the approach becomes integrated into their routine clinical practice over time. Focus groups will be audio-recorded and transcribed verbatim. Two complementary analytic strands will be conducted to examine the clinical and implementation pathways.

For the clinical strand, data will be analyzed deductively using the Rehabilitation Treatment Specification System (RTSS) to specify Mini-KIDS treatment components in terms of treatment ingredients, targets, and hypothesized mechanisms of action (Van Stan et al., 2019). Analysis will occur iteratively between successive focus groups. Emerging RTSS-informed specifications and hypothesized relationships will be brought back to participants in subsequent discussions, allowing participants to elaborate on, challenge, and refine the developing specification of Mini-KIDS treatment components and their hypothesized relationships.

For the implementation strand, data will first be coded deductively using Normalization Process Theory (NPT) to better understand at how participants make sense of, engage with, enact, and appraise Mini-KIDS within their clinical settings (May et al., 2018). Following deductive coding, an inductive analysis within and across NPT constructs will be conducted to identify Mini-KIDS-specific implementation mechanisms and patterns that characterize how the approach becomes embedded in routine clinical practice (May et al., 2022). Changes and continuities in these mechanisms and patterns across the five timepoints will also be examined.

### 2.7 Study 4: Clinical trajectories among children receiving Mini-KIDS

#### Aim

To explore trajectories of candidate clinical outcomes over 24 months among CWS receiving Mini-KIDS and their families in Québec, and to characterize the timing, variability, and patterns of change across outcomes potentially relevant to the Mini-KIDS clinical pathway.

#### Design

Prospective longitudinal observational study involving repeated quantitative assessments over 24 months. Mini-KIDS will be delivered by participating SLPs as part of routine clinical care.

#### Participants

Children aged 2 to 6 years who stutter and receive Mini-KIDS as part of routine clinical care, along with their parents. For study classification purposes, children will be considered to be receiving Mini-KIDS when their treating SLP identifies Mini-KIDS as the primary approach guiding their care. Consistent with real-world clinical practice, children with concomitant conditions will not be excluded (Finlay, Talla, et al., 2025). Approximately 20 to 30 child–parent dyads will be recruited.

#### Data collection and analysis

Quantitative data will be collected at baseline (T0), 3 months (T1), 6 months (T2), 12 months (T3), and 24 months (T4). The first three assessments provide closer measurement of clinical trajectories during the first six months of care, while the 12- and 24-month assessments allow examination of their longer-term evolution. Candidate clinical outcomes were selected to capture change across multiple domains potentially relevant to the Mini-KIDS clinical pathway, including stuttering, responses to stuttering, everyday communication, and child and family well-being. Table 2 summarizes the outcomes, measures, respondents, and assessment timepoints of the longitudinal observational study.

**Table 2.** Constructs, instruments and timepoints of the prospective longitudinal observational study.

| Constructs | Instruments | Timepoints |  |  |  |  |  |
|  |  | Responder | Baseline (T0) | 3-mo post (T1) | 6-mo post (T2) | 12-mo post (T3) | 24-mo post (T4) |
|---|---|---|---|---|---|---|---|
| Demographics | General development | Pc | X |  |  |  |  |
|  | Stuttering related | Pc | X |  |  |  |  |
|  | CBQ-VSF | Pc | X |  |  |  |  |
| Stuttering and communication | Personal narrative task | Cl | X | X | X | X | X |
|  | Stuttering SR scale | P, Cl | X | X | X | X | X |
|  | KiddyCAT | C | X | X | X | X | X |
|  | PalinPRS | P, Pc | X | X | X | X | X |
|  | SCESS | P | X | X | X | X | X |
| Child’s well-being | Preschool Anxiety Scale (PAS) | Pc | X | X | X | X | X |
|  | PROMIS Global health | Pc | X | X | X | X | X |
|  | PROMIS Peer relationships | Pc | X | X | X | X | X |
|  | PROMIS Positive affect | Pc | X | X | X | X | X |
|  | PROMIS Sleep disturbance | Pc | X | X | X | X | X |
| Parent’s well-being | Parental Stress Scale (PSS) | P | X | X | X | X | X |
| Acceptability, Appropriateness, Feasibility | Acceptability of Intervention Measure (AIM) | P |  | X | X |  |  |
|  | Intervention Appropriateness Measure (IAM) | P |  | X | X |  |  |
|  | Feasibility of Intervention Measure (FIM) | P |  | X | X |  |  |

Note. P = Parent; C = Child; Pc = Parent report of child; Cl = Clinician.

Each assessment timepoint will begin with a personal narrative (PN) task, as described by Dionne and Rezzonico (2025), conducted between a research team member and the child. The research team member will first provide a modeled narrative on selected themes to engage the child and support task understanding. The child will then be invited to produce their own narrative.

The PN task will serve both as a measure of narrative macrostructure and as a standardized context for obtaining a speech sample from which stuttering severity will be rated by the parent and research team member using the 0–10 Severity Rating (SR) scale used in the Lidcombe Program, where 0 represents no stuttering and 10 represents extremely severe stuttering (Onslow et al., 2020). If a child is unable to engage in the narrative task, an alternative speech sample will be collected using supported elicitation strategies (e.g., conversational prompts or visual supports) to permit a SR rating.

Candidate clinical outcomes assessed longitudinally will include:

- The Communication Attitude Test for Preschool and Kindergarten Children Who Stutter (KiddyCAT), a 12-item child-report measure of communication attitudes (Vanryckeghem et al., 2005).
- The Palin-Parent Rating Scale (Palin-PRS), a 19-item questionnaire assessing the impact of stuttering on the child and family context (Millard & Davis, 2016). It comprises three factors assessing (1) the impact of stuttering on the child, (2) stuttering severity and its impact on parents, and (3) parents’ knowledge about stuttering and confidence in supporting their child.
- The Satisfaction with Communication in Everyday Situation Scale (SCESS), a single-item parent-report measure assessing satisfaction with the child’s communication in everyday situations (Karimi et al., 2018).
- The Preschool Anxiety Scale (PAS), a questionnaire assessing anxiety symptoms in young children across common anxiety domains. For this study, three specific subscales will be administered: generalized anxiety (5 items), social anxiety (6 items), and separation anxiety (5 items) (Edwards et al., 2010).
- The PROMIS Parent Proxy Global Health, a 7-item questionnaire assessing a child’s overall health from the parent’s perspective (Forrest et al., 2014).
- The PROMIS Parent Proxy Peer Relationships, a 7-item questionnaire assessing the quality of a child’s relationships with peers (Varni et al., 2012).
- The PROMIS Parent Proxy Positive Affect, a 4-item questionnaire assessing a child’s positive emotions as perceived by a parent (Forrest, Ravens-Sieberer, et al., 2018).
- The PROMIS Parent Proxy Sleep Disturbance, a 4-item questionnaire assessing a child’s sleep quality and sleep-related difficulties as reported by a parent (Forrest, Meltzer, et al., 2018).
- The Parental Stress Scale (PSS), a 18-item questionnaire measuring parents’ perceived stress associated with their parenting role (Bakhos et al., 2023; Berry & Jones, 1995). Items cover both positive (e.g., emotional benefits) and negative (e.g., demands, restrictions) aspects of parenting.

In addition to candidate clinical outcomes, at 3 months (T1) and 6 months (T2), parents will complete three brief measures of implementation outcomes:

- The Acceptability of Intervention Measure (AIM), a 4-item questionnaire assessing the overall perceived acceptability of the intervention (Weiner et al., 2017)
- The Intervention Appropriateness Measure (IAM), a 4-item questionnaire assessing the overall perceived fit or relevance of the intervention (Weiner et al., 2017)
- The Feasibility of Intervention Measure (FIM), a 4-item questionnaire assessing the overall extent to which the intervention can be successfully used (Weiner et al., 2017)

Finally, at baseline (T0), participants will complete the following demographic and child characteristic measure:

- The Children’s Behavior Questionnaire-Very Short Form (CBQ-VSF), a 36-item parent-report measure assessing temperament (Putnam & Rothbart, 2006).

Quantitative data will be analyzed using descriptive and exploratory longitudinal analyses to examine changes in candidate clinical outcomes across timepoints. For each outcome, distributions and summary statistics will be examined at each timepoint, and within-participant change will be described across repeated assessments. Individual trajectories will be visualized graphically. Given the exploratory nature and anticipated sample size of this study, analyses will focus on describing clinical trajectories and potential patterns of change over time rather than confirmatory hypothesis testing or estimation of treatment effectiveness.

### 2.8 Study 5 : Parent acceptability of Mini-KIDS

#### Aim

To explore parents’ experiences of Mini-KIDS and characterize the dimensions of acceptability that shape their perceptions of and engagement with the approach.

#### Design

Qualitative study involving individual semi-structured interviews with parents approximately six months after their child begins receiving Mini-KIDS.

#### Participants

Parents or caregivers of children who have been receiving Mini-KIDS as part of routine clinical care for approximately six months will be eligible to participate, regardless of whether they participate in Study 4. For each family, the parent or caregiver who has been most directly involved in the child’s Mini-KIDS care will be invited to participate. A target sample of approximately 15 participants will be recruited.

#### Data collection and analysis

Semi-structured interviews will explore parents’ experiences of Mini-KIDS, including their perceptions of the approach, its fit with their child and family, and factors shaping their engagement with it. Interview questions will be informed by the Theoretical Framework of Acceptability (TFA) (Sekhon et al., 2017), which has increasingly been applied to guide the evaluation of healthcare interventions (Ghiglieri et al., 2026). Prior to the interview, participants will complete the TFA questionnaire, an eight-item measure based on the TFA constructs (Sekhon et al., 2022), which will be used to inform participant-specific probes during the interview.

Analysis will combine deductive and inductive approaches (Gale et al., 2013). Using LibreQDA, data will first be coded deductively using the seven TFA constructs. Within each construct, inductive analysis will then be used to identify Mini-KIDS-specific patterns in how parents experience and evaluate the approach. Data that are relevant to acceptability but not adequately captured by the TFA will be analyzed inductively to identify additional dimensions or considerations. Findings will be used to characterize the acceptability of Mini-KIDS from the parent perspective and to inform the implementation pathway of the integrated LM.

### 2.9 Integration and development of the clinical and implementation logic model

Findings from the five studies will be integrated to develop an integrated clinical and implementation LM of Mini-KIDS, using the IRLM with Clinical Intervention as an organizing structure (see Figure 1) (Smith et al., 2020). Integration will extend beyond the placement of findings within individual logic model components. Evidence across studies will be compared and connected to specify hypothesized relationships among components and to identify convergence, complementarity, and tensions across data sources (Fetters et al., 2013; Merle et al., 2026).

**Figure 1.**
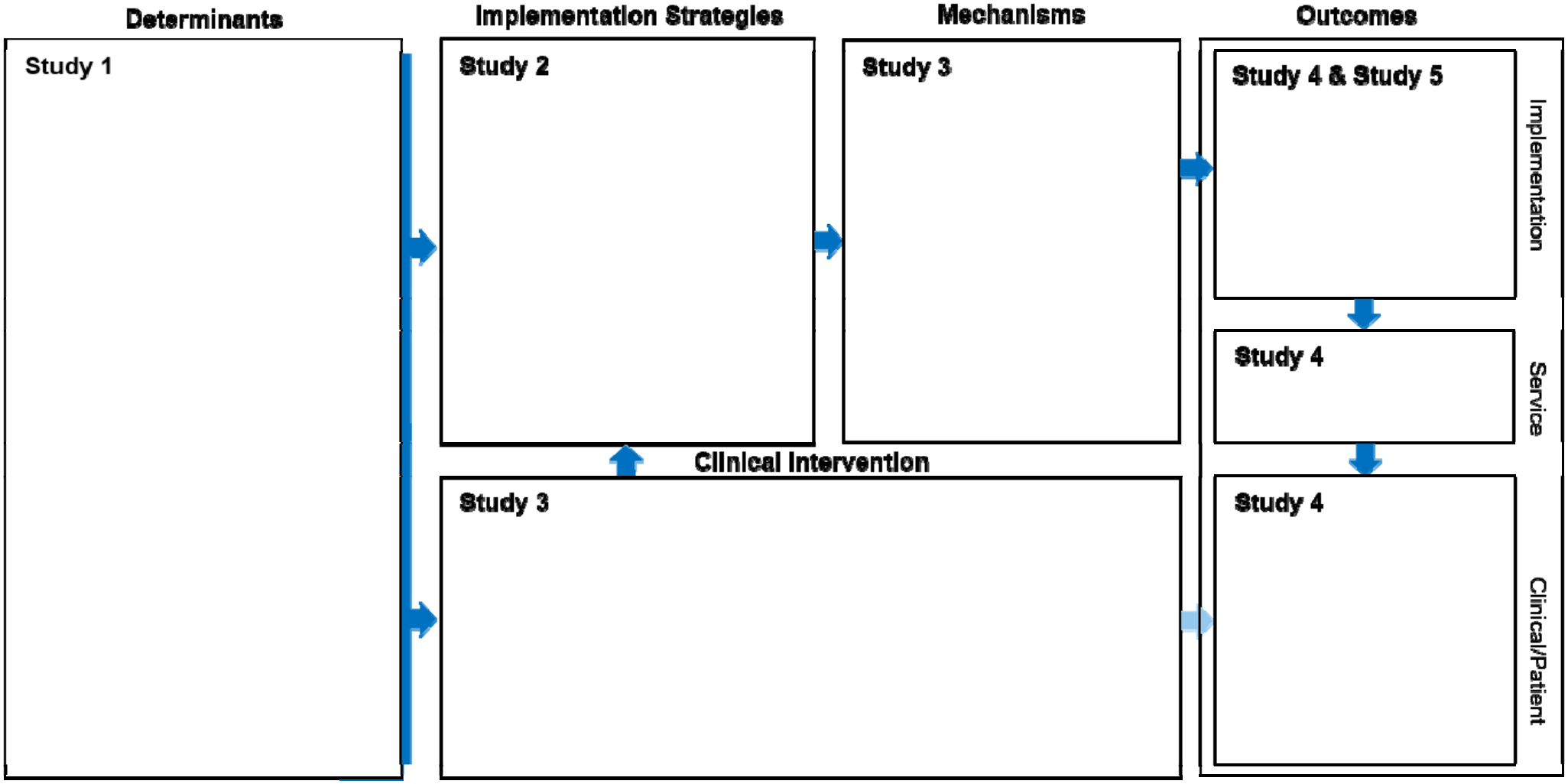
Application of the Implementation Research Logic Model (IRLM) with Clinical Intervention to the Mini-KIDS study. The figure illustrates how evidence generated across the five studies will inform components of the clinical and implementation pathways. Adapted from Smith et al. (2020).

On the implementation pathway, TDF-informed determinants identified in Study 1 will be considered in relation to the implementation strategies generated and prioritized by SLPs in Study 2, the NPT-informed implementation mechanisms examined in Study 3, and implementation outcomes examined in Studies 4 and 5. For the implementation strategies, rather than assuming a direct correspondence between determinants and implementation strategies, integration will examine how practitioner-generated strategies relate to both the barriers and facilitators identified in Study 1 and the implementation mechanisms identified in Study 3. This approach recognizes that strategies may address barriers or capitalize on existing facilitators (Balis & Houghtaling, 2023), while also considering how strategies may act upon the implementation mechanisms through which practices become embedded and sustained (May et al., 2025). Convergence and divergence between strategies prioritized by practitioners and those theoretically suggested by identified determinants and mechanisms will inform the specification of hypothesized determinant-strategy-mechanism relationships within the LM.

On the clinical pathway, RTSS-informed treatment components and hypothesized relationships among treatment ingredients, targets, and mechanisms of action identified in Study 3 (Hart et al., 2019), will be considered alongside trajectories of candidate clinical outcomes observed in Study 4. Through this integrative process, candidate outcomes will be positioned within the clinical pathway according to their hypothesized role as proximal, intermediate, or distal outcomes, and relationships linking treatment ingredients, targets, mechanisms of action, and outcomes will be specified.

Relationships between the clinical and implementation pathways will then be examined, considering both how implementation determinants, strategies, and mechanisms may shape the enactment of Mini-KIDS treatment components (Lewis et al., 2022; Smith et al., 2020), and how characteristics and experiences of the clinical intervention may, in turn, shape its implementation (Lewis et al., 2021).

## 3 Discussion

To our knowledge, this study protocol is the first to develop and empirically refine an integrated clinical and implementation LM for Mini-KIDS while examining its introduction into a new healthcare context. By integrating principles from program evaluation and implementation science, the study aims to generate an empirically informed account of both how Mini-KIDS is hypothesized to produce clinical change and how it becomes integrated into routine clinical practice. Integrating these two pathways also provides a means of examining how implementation processes may shape the enactment of the clinical approach and, in turn, how hypothesized clinical pathways are realized in routine practice (Smith et al., 2020). This work complements ongoing efforts to evaluate the effectiveness of Mini-KIDS. KIDS, from which Mini-KIDS was adapted, has demonstrated beneficial effects in a randomized controlled trial (RCT) with school-age children, including statistically significant improvements in the overall impact of stuttering and measures of stuttering severity (Kohmäscher et al., 2023), while Mini-KIDS is currently being evaluated alongside other approaches for preschool stuttering within the TreatPaCS RCT (Leclercq et al., 2024).

More broadly, this protocol responds to growing calls for greater attention to intervention theories and mechanisms of change in stuttering research (Ratner & Brundage, 2025). Although early childhood stuttering interventions have demonstrated beneficial effects (Sjøstrand et al., 2021), the assumptions linking intervention activities to intended outcomes often remain implicit. As noted by Onslow et al. (2025), “randomized clinical trials in the field have focused almost exclusively on stuttering severity reduction with early stuttering […], [which] carries the tacit assumption that stuttering reduction is the ideal way to prevent the development of a range of negative outcomes from stuttering” (p.7). This observation raises an important mechanistic question: if the ultimate goal of early intervention is to prevent or mitigate such negative outcomes, through which processes might this actually occur? Reducing stuttering severity represents one possible pathway, and may prove important for some outcomes, but it need not be assumed a priori to be the only pathway through which early intervention may influence children’s longer-term experiences (Onslow et al., 2025). Explicit intervention theories make these assumptions available for empirical examination by specifying how particular treatment ingredients are expected to act on specific targets, through which mechanisms, and with what subsequent consequences (Van Stan et al., 2019). Such an approach extends the question of whether an intervention reduces stuttering to ask how intervention activities produce different forms of clinically meaningful change.

The need to articulate these pathways becomes particularly important as the range of outcomes considered meaningful in stuttering intervention broadens. Contemporary accounts increasingly emphasize outcomes beyond observable fluency, including communication, participation, comfort, confidence, spontaneity, and quality of life (Byrd et al., 2024; Sisskin et al., 2026). As Bernstein Ratner (2018) argued, the field needs to move beyond asking which intervention is “best” toward understanding “who does better with what intervention approach” (p. 19). Changes in how therapeutic goals are conceptualized and pursued also raise an implementation challenge. This challenge is particularly relevant given longstanding variability in SLPs’ experience, knowledge, skills, and confidence in delivering stuttering intervention, with these clinician-level factors potentially shaping how therapeutic approaches are selected and enacted in practice (Alegre et al., 2025; Bridgman & Erickson, 2025). As such, Chang et al. (2025) specifically identified implementation science as a priority for stuttering treatment and asked how the field might “break the cycle of focusing only on fluency by speech-language pathologists” (p. 25). These questions point to the need to understand both how interventions are hypothesized to produce different forms of change for different individuals and how the therapeutic approaches intended to produce such change are understood and enacted in clinical practice (Czosnek et al., 2022; Merle et al., 2026).

The resulting *Mini-KIDS in Québec* LM should nevertheless be understood as an empirically informed theoretical model rather than a causal model validated by the present study. The multiphase design allows relationships within and between the clinical and implementation pathways to be specified using complementary sources of evidence and examined longitudinally as implementation unfolds. However, the relatively small and context-specific samples limit the transferability of individual findings, while the observational design of the clinical outcomes study precludes causal attribution of observed changes to Mini-KIDS. At the same time, studying Mini-KIDS under routine clinical conditions allows the evaluation to capture variation in how the approach is enacted across practice settings. While variation from prescribed intervention delivery has been conceptualized as *therapist drift* in the stuttering literature (O’Brian et al., 2023; Ross et al., 2026), implementation science distinguishes potentially appropriate adaptations from modifications that may compromise intervention fidelity (Albers et al., 2024; Terrana et al., 2024; Wiltsey Stirman et al., 2019). Rather than treating clinical variation a priori as undesirable drift, the present design draws on clinicians’ expertise and clinical reasoning to examine how and why Mini-KIDS is adapted in practice (Chambers, 2023; Leeman & Sandelowski, 2012). In doing so, the progressive refinement of the LM may help identify which intervention functions need to be preserved and where flexibility in their delivery is possible. Together with the identification of implementation determinants, strategies, and mechanisms, this knowledge may also provide a foundation for developing implementation resources and guidance to support the introduction of Mini-KIDS in other regions and countries. More broadly, the model will provide a basis for subsequent studies designed to test and further refine these hypothesized relationships and examine their applicability across healthcare systems and international contexts.

## 4 Ethics and Dissemination

Ethical approval for this study was obtained from the *Comité d’éthique de la recherche en réadaptation et en déficience physique* (Research Ethics Committee for Rehabilitation and Physical Disability) of Santé Québec Centre-Sud-de-l’Île-de-Montréal (MP-50-2026-2449). Informed consent will be obtained from all adult participants prior to participation. For children participating in the study, informed consent will be obtained from a parent or legal guardian, and children’s willingness to participate will be respected throughout data collection, consistent with their developmental capacity. Participation will be voluntary, and participants may withdraw from the study at any time without affecting the clinical services they receive. Study data will be handled confidentially and stored in accordance with institutional requirements.

Findings will be disseminated through peer-reviewed publications and presentations at national and international conferences in stuttering, speech-language pathology, rehabilitation, and implementation science. Knowledge mobilization to clinical audiences will occur throughout the study, particularly through Québec’s community of practice in stuttering and cluttering, providing opportunities to share emerging findings and discuss their implications for clinical practice. Implementation strategies and resources developed through the project will also be freely made available to SLPs through the *Mini-KIDS in Québec* website (https://minikids.ca), supporting their continued access and use beyond the study period.

## Data Availability

This manuscript describes the protocol for the Mini-KIDS in Quebec study. It reports no study results and has no associated dataset to share.

